# Attenuated gait-phase-related spectral dynamics in early Parkinson’s disease

**DOI:** 10.64898/2026.12.12.26370320

**Authors:** Manca Peskar, Aleksandar Miladinović, Nina Omejc, Anna Wunderlich, Paolo Manganotti, Bettina Wollesen, Klaus Gramann, Uros Marusic

## Abstract

Gait impairments in Parkinson’s disease (PD) become more pronounced when walking is combined with a cognitive task (dual-tasking) or constrained by the environment. However, it is not well understood how the disease, cognitive load, and environmental constraints interact during walking, and how this interaction is reflected in cortical activity.

In this cross-sectional study, 11 individuals with PD (61.7 ± 6.5 years; 4 women) and 13 healthy controls (HC; 63.0 ± 6.8 years; 5 women) completed a walking task, manipulating task condition (single- vs. cognitive–motor dual-task) and lane width (wide vs. narrow). A 128-channel mobile electroencephalography (EEG) synchronized with motion capture recorded neural activity, and gait-phase-related spectral modulations were analysed using cluster-based permutation statistics.

During dual-task walking, all participants walked more slowly and showed increased stride time, double-support time, and swing-phase variability. Compared to HC, participants with PD walked more slowly, showed longer double-support times, and exhibited reduced gait-phase-related beta and low-gamma desynchronization during the swing phase at central and frontal midline electrodes. Participants subjectively prioritized the cognitive task, consistent with preserved cognitive performance despite gait deterioration.

Both PD and dual-tasking promoted a cautious gait pattern. Attenuated cortical modulation in early-stage PD may reflect disrupted timing linked to altered afferent feedback. Future studies should assess more challenging tasks to clarify compensatory strategies and the potential translational value of cortical gait markers.

## INTRODUCTION

Parkinson’s disease (PD) is a progressive neurodegenerative disorder characterized by the loss of dopaminergic neurons within the basal ganglia, causing disruptions in cortico-basal ganglia networks that regulate movement (Binns et al., 2025; Zhai et al., 2023). One of the most disabling motor manifestations of PD is impairment of gait and postural stability. People with PD typically exhibit slower walking speed, shorter stride length, and increased time spent in double-support phases of the gait cycle, reflecting compensatory mechanisms aimed at maintaining balance (Bonacina et al., 2024; Zanardi et al., 2021). These gait disturbances are clinically important because they are strongly associated with instability, falls, and reduced independence in daily life (Creaby & Cole, 2018), and remain among the most challenging symptoms to manage therapeutically (Müller et al., 2019).

Although walking has been considered largely automatic, accumulating evidence indicates that locomotion requires substantial contributions from higher-order cognitive processes such as executive control and attention. In healthy individuals, locomotion is partly automated by subcortical and spinal locomotor circuits; however, cortical networks play an important role in adapting gait to environmental demands and maintaining balance (Takakusaki, 2017; Yogev-Seligmann et al., 2008). In PD, degeneration of frontostriatal circuits reduces the automaticity of gait, forcing individuals to recruit greater attentional resources to regulate locomotion (Gilat et al., 2017; Wu et al., 2015). As a result, especially for people with PD, walking becomes more susceptible to interference when concurrent cognitive demands are introduced.

The interaction between cognitive and motor processes during walking is commonly examined using dual-task (DT) paradigms, where locomotion is performed simultaneously with an additional cognitive task. A large body of literature demonstrates that individuals with PD experience significantly greater DT interference than healthy controls (HC), including reductions in gait speed, increased gait variability, and impaired step coordination (Al-Yahya et al., 2011; Beauchet et al., 2017; O’Shea et al., 2002; Woollacott & Shumway-Cook, 2002; Yogev et al., 2005; Yogev-Seligmann et al., 2008). These impairments are widely interpreted as reflecting competition for limited attentional resources between cognitive processing and motor control (Kelly et al., 2012; Peskar et al., 2025; Yogev-Seligmann et al., 2008). Importantly, deficits in DT walking as opposed to the single-task (ST) walking have been associated with increased fall risk and reduced mobility in individuals with PD (Kelly et al., 2012; Plotnik et al., 2011).

Environmental constraints can further exacerbate cognitive–motor interference during walking. Navigating through narrow spaces requires precise visuomotor coordination and continuous integration of visual information to guide foot placement and avoid obstacles. Such visuospatial demands place additional cognitive load on locomotor control. Studies investigating gait under constrained conditions have shown that individuals with PD slow their walking speed and exhibit altered gait patterns when passing through narrow doorways or corridors, highlighting the importance of visual processing for locomotor control (Almeida & Lebold, 2010; Cowie et al., 2010; Doan et al., 2013; Gómez-Jordana et al., 2018).

While behavioural studies have provided substantial insight into cognitive–motor interference during locomotion, the neural mechanisms underlying these deficits remain incompletely understood. Mobile Brain/Body Imaging (MoBI) has recently emerged as a powerful method for investigating cortical dynamics during natural walking (Gramann et al., 2011, 2014; Makeig et al., 2009). In particular, event-related spectral perturbation (ERSP) analysis enables quantification of changes in oscillatory power relative to gait events such as heel strike or toe-off, thereby revealing the temporal dynamics of cortical involvement across the gait cycle (Jacobsen & Ferris, 2023; Seeber et al., 2014; Weersink et al., 2021).

ERSP analysis related to the gait-cycle captures patterns of event-related desynchronization (ERD) and event-related synchronization (ERS) in different frequency bands, which reflect dynamic modulation of neuronal populations engaged in sensorimotor processing. Studies have shown that human walking is associated with characteristic phase-dependent modulations in mu (8–12 Hz) and beta (13–30 Hz) rhythms over the sensorimotor cortex. During movement phases such as step initiation or limb swing, these rhythms typically exhibit desynchronization, reflecting increased cortical excitability and motor command generation. Conversely, synchronization tends to occur during phases requiring postural stabilization and sensorimotor integration (Jacobsen & Ferris, 2023; Richer et al., 2024).

More recent studies have demonstrated that oscillatory activity within the beta and gamma frequency ranges is modulated at specific phases of the gait cycle and localized to cortical regions involved in locomotor control, including primary motor cortex, premotor cortex, and supplementary motor area. These oscillations are thought to reflect neural processes related to motor planning, sensory feedback integration, and interlimb coordination during walking (Nordin et al., 2020; Richer et al., 2024). In addition, increases in theta-band activity in frontal regions have been linked to cognitive control and balance monitoring during challenging locomotor tasks (Peterson & Ferris, 2018).

Efficient locomotion depends on the continuous integration of afferent sensory feedback (e.g., proprioceptive, vestibular, and visual inputs) with efferent motor commands that regulate muscle activation and postural adjustments (Horak, 2006; Takakusaki, 2017). Oscillatory cortical activity is thought to coordinate this sensorimotor communication by facilitating functional connectivity between cortical motor areas, sensory regions, and subcortical locomotor circuits (Buzsáki, 2006; Fries, 2015). Disruptions in these oscillatory dynamics may impair the flow of information between sensory and motor systems, leading to delayed or inaccurate motor responses during locomotion. In PD, abnormal synchronization within basal ganglia–cortical networks has been associated with impaired movement initiation and reduced adaptability of motor control (Hammond et al., 2007; Jenkinson & Brown, 2011). Consequently, alterations in gait-phase-related ERSP patterns may reflect deficits in sensorimotor integration that compromise postural stability and increase the risk of falling.

Understanding these neural mechanisms is particularly important in situations that impose considerable cognitive and sensorimotor demands, such as walking in physically constrained environments or walking while simultaneously performing a cognitive task (Protzak & Gramann, 2021). Investigating the interaction between environmental constraints, cognitive load, and cortical oscillatory dynamics may therefore provide critical insights into the neural basis of gait instability in PD.

The present study investigated cognitive–motor DT walking in individuals with PD and HC using a 2 × 2 × 2 experimental design manipulating group (PD vs. HC), walking lane width (wide vs. narrow), and task condition (ST walking vs. DT walking with a visual discrimination task). Behavioural outcomes included spatiotemporal gait parameters (gait speed, double-support time, and swing-phase duration) and visual-cognitive performance measures (reaction times and error rates). In addition, electroencephalography (EEG) was recorded during walking to examine gait-phase-related spectral modulation, enabling investigation of cortical processes underlying cognitive–motor interference during locomotion.

Based on previous literature, we hypothesized that individuals with PD, compared to HCs, would exhibit (a) performance decrements, particularly under physically constrained and DT walking conditions; and (b) altered gait-phase-related cortical oscillatory activity reflecting impaired sensorimotor integration.

These hypotheses correspond to those of the published study protocol (Marusic et al., 2023), which predicted poorer ST performance and greater DT costs in PD, most pronounced in the most demanding condition (DT walking on the narrow lane), and altered, specifically exaggerated, movement-related beta-band synchronization in PD. The protocol specified gait speed, double-support time, stride-time and step-to-step variability, visual discrimination performance, subjective workload (NASA-TLX), and gait-phase-related spectral modulation following the approach of Seeber et al. (2014), which characterizes beta and low-gamma modulation across the gait cycle. Swing phase time and stepping errors were not specified in the protocol and are reported as exploratory.

## METHODS

### Participants

Of the initially recruited 22 participants with early-stage PD (mean age *M* = 63.2, *SD* = 6.4 years; 10 women) and 27 HC (mean age *M* = 65.4, *SD* = 6.7 years; 15 women), this study was conducted on 11 participants with early-stage PD and 13 age- and sex-matched HC; dropout was due to failure to meet the inclusion criteria at the screening visit (PD: 1; HC: 4, i.e., MoCA score below 24 points [ *n* = 2] or health-related reasons [*n* = 2]), impaired colour discrimination which precluded the visual task (PD: 3, HC: 1), insufficient quality of mobile EEG data (HC: 2), or technical problems during data collection (PD: 7, HC: 7), namely loss of synchronization between recording streams, dropout of either stream, displacement of the motion trackers, or all event markers of a condition collapsing onto the first recorded sample. Data were collected between January and December 2023. Participants’ characteristics are displayed in Table 1. The participant flow is shown in Supplementary Figure S1.

**Table 1.** Participants’ characteristics separated per group.

|  | **HC** | **PD** | ***p*** |
|---|---|---|---|
| N (of which women) | 13 (5) | 11 (4) |  |
| Age *(M ± SD) [years]* | 63.0 ± 6.8 | 61.7 ± 6.5 | .645 |
| Height *(M ± SD) [cm]* | 174.5 ± 7.2 | 175.2 ± 6.2 | .808 |
| Body mass *(M ± SD) [kg]* | 80.6 ± 13.9 | 77.1 ± 14.4 | .553 |
| Education *(M ± SD) [years]* | 15.2 ± 4.0 | 11.6 ± 3.6 | **.035** |
| SPPB Score *(M ± SD) [points]* | 11.9 ± .4 | 9.8 ± 1.7 | **<.001** |
| MoCA Score *(M ± SD) [points]* | 27.1 ± 1.3 | 28.0 ± 1.7 | .153 |
| *MDS-UPDRS total (M ± SD) [points]* | *n.a.* | 32.1 ± 18.3 |  |
| MDS-UPDRS Part III (M ± SD) [points] | *n.a.* | 17.7 ± 8.1 |  |
| Levodopa equivalent dose (*M ± SD*) [mg/day] | *n.a.* | 339.0 ± 67.2<sup>a</sup> |  |
| Number of retired participants | 7 | 5 |  |
| Number of drug-treated comorbidities: |  |  |  |
| Hypertension | 2 | 6 |  |
| Diabetes | 0 | 1 |  |
| Cardiac condition | 1 | 2 |  |
| Metabolic condition | 0 | 2 |  |
| Depression | 0 | 1<sup>b</sup> |  |

Abbreviation: SPPB – Short Physical Performance Battery, MoCA – Montreal Cognitive Assessment, MDS-UPDRS – Movement Disorder Society – Unified Parkinson’s Disease Rating Scale, n.a. – not applicable. <sup>a</sup> Calculated according to Jost et al. (2023); *n* = 10 medicated participants, one participant was drug-naïve. <sup>b</sup> Depressive symptoms related to PD; no major depressive disorder.

Inclusion criteria for the participants were (a) Montreal Cognitive Assessment (MoCA) score ≥ 24 points; (b) Short Physical Performance Battery (SPPB) score ≥ 8 points; (c) age range between 50 and 75 years; (d) no colour blindness; (e) living independently in the community. Additionally, inclusion criteria for the HC group encompassed (f) no diagnosis of cognitive or movement disorder, while for the participants with PD, the following were considered: (f) diagnosed according to the last International Movement Disorder Society Unified Parkinson’s Disease Rating Scale (MDS-UPDRS) criteria (2015), (g) duration of the diagnosis 5 years or less, (h) score of 1 or 2 on the Hoehn and Yahr scale, and (i) an akinetic-rigid or mixed motor phenotype. Because recruitment of eligible individuals in the early stage of PD was slower than anticipated, one participant with a tremor-dominant phenotype exhibiting mild tremor was also included. Dopamine transporter imaging (DaTSCAN), listed as an inclusion criterion in the study protocol, was not available for all participants; the diagnosis was therefore established clinically by a movement disorder specialist. All participants had normal or corrected-to-normal vision and were right-handed. Exclusion criteria for both groups were (a) Hoehn and Yahr stage > 2 (PD group); (b) any acute or untreated chronic disease, particularly of the peripheral or central nervous system, heart or respiratory failure, severe osteoarthritis, or major psychiatric illness such as major depressive disorder (depressive symptoms attributable to PD were not exclusionary); (c) MoCA score < 24 points; (d) severe disabling tremor; (e) recurrent falls; (f) impaired vision not corrected by visual aids; and (g) SPPB score ≤ 7 points. Ten of the 11 participants with PD were on stable dopaminergic medication, and one participant was drug-naïve. The mean levodopa equivalent dose of the medicated participants was calculated according to Jost et al. (2023) (Table 1 and Supplementary Table S7). Participants were asked to attend the sessions in their usual ON state.

Medication intake during the session was permitted, and when participants reported feeling in a suboptimal state, testing was paused until the medication had taken effect. HCs were recruited by word of mouth and through the Research Centre’s database, while the participants with PD were recruited via the Clinical Unit of Neurology, University of Trieste.

### Ethics & consent

The investigation adhered to the ethical principles set forth in the 1964 Declaration of Helsinki as well as Good Clinical Practice guidelines. The study protocol received approval from the Institutional Review Board of Trieste University Hospital – ASUGI in Trieste, Italy (ASUGI protocol no. 106/2021). This study was registered prospectively at ClinicalTrials.gov (NCT05477654; registered July 26, 2022). Written informed consent was obtained from all participants prior to inclusion. Participant data and records were securely maintained and labelled exclusively with coded identification numbers to protect confidentiality.

### Deviations from the published protocol

This report concerns the overground walking experiment of a larger multi-experiment protocol (Marusic et al., 2023), which additionally included semi-tandem stance and isometric knee-extension tasks, high-density electromyography, and event-related potential analyses; those outcomes are reported separately (Omejc et al., 2025; Peskar et al., 2025). The following deviations from the published protocol and from the trial registration (ClinicalTrials.gov, NCT05477654) occurred. (a) Sample size. The protocol specified *N* = 42 (21 per group), based on an a priori power analysis for the whole multi-experiment study (G*Power; repeated-measures ANOVA, within–between interaction; *f* = 0.20, α = .05, 1 − β = .80, two groups, three measurements, correlation among repeated measures of .50). The trial registration, completed before this calculation was finalized for the published protocol, listed an estimated enrolment of 60. As anticipated in the protocol, recruiting individuals in the early stage of PD in the Trieste region proved slow, and the multimodal recording set-up was susceptible to technical failures. Of the 49 recruited participants, 24 provided complete and analysable data (see Participants and Supplementary Figure S1). A sensitivity analysis using the same assumptions indicated that, with *N* = 24, the study had 80% power to detect group × task interaction effects of *f* ≥ 0.30 (α = .05). (b) Age range. The eligibility criteria of the published protocol specify an age range of 50–75 years for both groups, and this range was applied. The narrower ranges stated in the protocol abstract (55–75 years) and, for healthy controls, in the trial registration (55–70 years) are clerical inconsistencies that were not corrected before publication. In practice, the difference concerned one participant per group (both aged 51 years); all other participants were aged between 55 and 75 years. (c) Dual-task costs. Rather than computing relative DT costs, DT effects were tested directly as the main effect of task and the group × task interaction within the factorial model, which addresses the same question while avoiding the distributional problems of ratio scores. (d) Gait events and additional measures. Gait events were detected from pressure insoles rather than from the foot-mounted inertial sensors (see Kinematic data). Swing phase time and stepping errors were not specified in the protocol and are reported as exploratory. (e) Clinical inclusion criteria. DaTSCAN was not available for all participants with PD, and one participant with a tremor-dominant phenotype was included (see Participants).

### Procedure and study design

This cross-sectional study was part of a broader investigation, as described in the study protocol (Marusic et al., 2023). After volunteering, prospective participants first completed a telephone screening to verify eligibility with respect to age and health status. For individuals with PD, clinical evaluation of health status was conducted prior to recruitment. Both groups were then invited to an in-person screening visit (M1), during which written informed consent was obtained, study procedures were explained, and baseline testing was completed. Baseline assessments comprised a demographic and health questionnaire, the Montreal Cognitive Assessment (MoCA), the Short Physical Performance Battery (SPPB), and, for participants with PD, the Movement Disorder Society–Unified Parkinson’s Disease Rating Scale (MDS-UPDRS). Additional details on these assessments are provided in the Secondary Measures section. Participants satisfying all inclusion criteria were subsequently scheduled for the measurement session (M2).

During session M2, EEG recordings were obtained (i) at rest while participants were seated with both eyes open and eyes closed conditions, measured at the start and the end of the session (>3 minutes each), and (ii) during the walking experiment. In the walking task, participants performed overground walking under four conditions (pseudorandomized and balanced across groups): single-task walking on a wide lane (80 cm; ST-wide), single-task walking on a narrow lane (40 cm; ST-narrow), DT walking on a wide lane (80 cm; DT-wide), and DT walking on a narrow lane (40 cm; DT-narrow). The cognitive component of the DT consisted of a continuous visual discrimination task, described in detail below, which was also performed as a single task in a seated condition (ST-visual). The experimental setup and conditions are illustrated in Figure 1.

**Figure 1.**
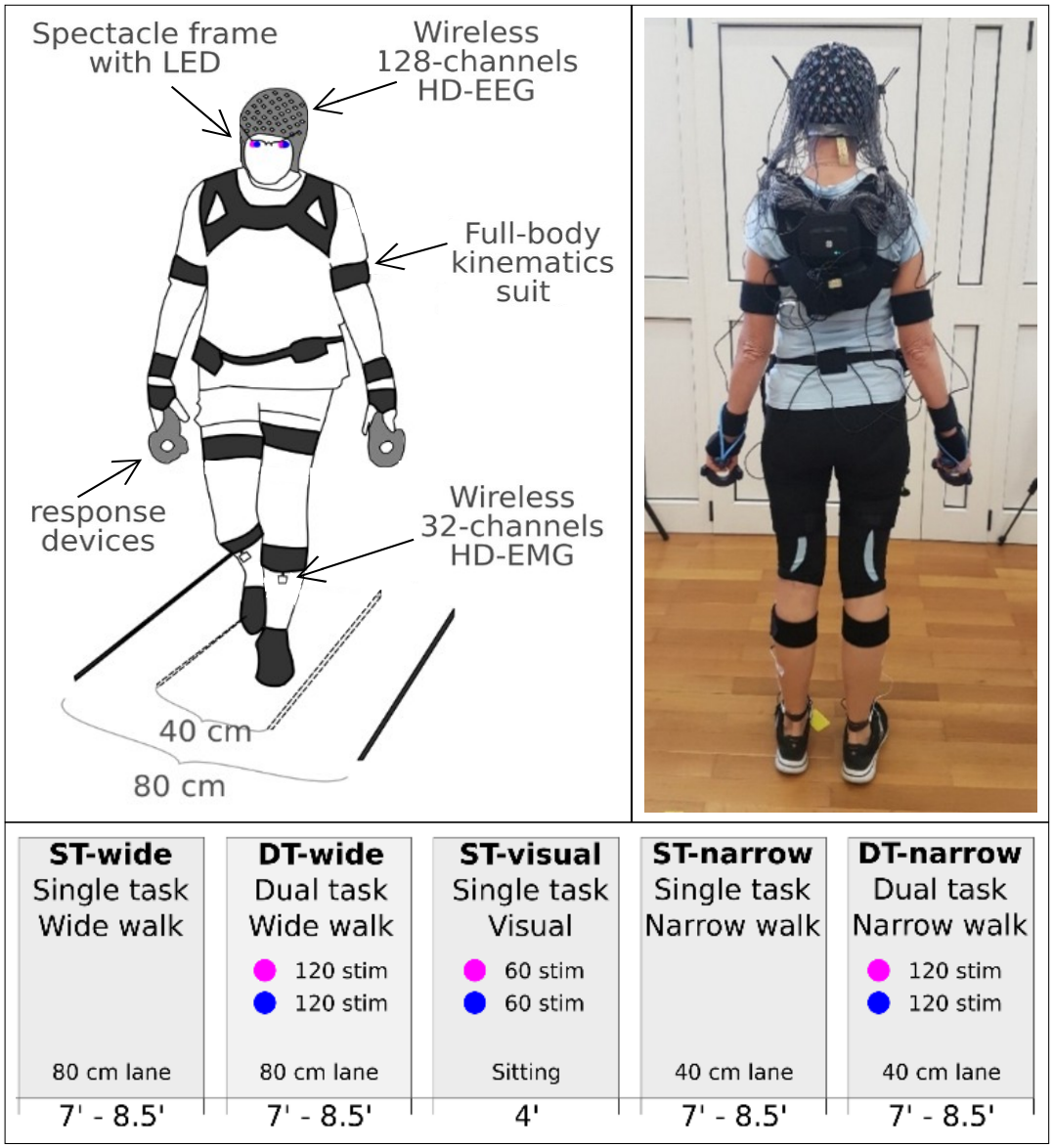
Experimental setup and conditions. Presented are (left) schematic frontside and (right) realistic backside experimental setup with the used equipment, and (bottom) graphical representation of cognitive–motor task conditions. Abbreviation: HD-EEG – high-density electroencephalography, HD-EMG – high-density electromyography, ST – single-task, DT – dual-task.

The study followed a mixed between-within factorial design with 2 [*group*: healthy vs. PD] x 2 [*task*: ST vs DT] x 2 [*width:* wide vs narrow] levels.

### Secondary Measures

The Montreal Cognitive Assessment (MoCA; Carson et al., 2018; Nasreddine et al., 2005) is a standardized screening instrument designed for the early identification of mild cognitive impairment (MCI). It evaluates multiple cognitive domains, including visuospatial abilities, executive functioning, memory, language, attention, abstraction, and orientation. The total possible score is 30 points.

The Short Physical Performance Battery (SPPB; (Guralnik et al., 1994; Ramírez-Vélez et al., 2021)) assesses lower-extremity physical function, with particular emphasis on balance, gait performance, muscle strength, and endurance. The maximum attainable score is 12 points, and a cutoff value of 8 is commonly applied to indicate frailty risk.

The Movement Disorder Society – Unified Parkinson’s Disease Rating Scale (MDS-UPDRS; Goetz et al., 2007) is a comprehensive clinical instrument used to quantify PD symptomatology, encompassing motor symptoms, non-motor experiences of daily living, and motor complications.

The NASA Task Load Index (NASA-TLX; Hart & Staveland, 1988) is a standardized measure of perceived workload encompassing six dimensions: mental demand, physical demand, temporal demand, performance, effort, and frustration. Participants indicated their perceived workload on a visual scale ranging from 1 to 21. The total workload score was calculated as the mean of the six subscales. The questionnaire was administered following each randomized condition of the overground walking task.

The Dual-Task Strategy Assessment was a modified version of the instrument developed by Wollesen et al. (2017). It comprised six closed-ended questions/statements addressing the strategy employed and the distribution of attentional resources during DT performance, requiring answers YES/CORRECT or NO/FALSE.

### The Cognitive-Motor Tasks & Behavioural Measures

The Task Description relates to the measurement day M2. The walking data were collected while participants walked at a self-selected speed along an 8 m lane, either of a wide (80 cm) or narrow (40 cm) width. Upon reaching the end of the lane, participants executed a 180° turn and reinitiated walking along the lane in the opposite direction. The total amount of the lanes walked for each walking condition was 48, amounting to a walking distance of 384 m per condition (approximately 420 m including turning segments). Each condition lasted approximately 7 to 9 minutes, including the time required for turns. Additionally, we manually recorded the number of stepping errors, defined as a step in which a foot touched or stepped across the line marking the lane width.

In both DT conditions, concurrently with walking as described above, participants performed a visual discrimination task. Participants carried a custom-made spectacle frame equipped with an LED light attached to each side about 16cm in front of the frame, positioned to stimulate the peripheral visual field. A total of 240 stimuli (120 magenta and 120 cyan) were presented on either the left or right side of the spectacles in equal proportion (50–50%). The response window was limited to 900 ms following stimulus onset, and responses were indicated by pressing the button on the controller held in either hand – right if the correct answer was cyan, and left if the correct answer was magenta. Fifty percent of stimuli requested a correct response ipsilaterally to the presentation side, and the other 50% requested a response contralaterally to the stimulus presentation side (laterality). Interstimulus intervals varied between 400 and 800 ms, while a total trial duration ranged from 1.4 to 1.8 s. If no response was provided within the predefined response window, the subsequent trial commenced after 900 ms. Five stimuli were presented per lane traversal. The condition concluded once the participant had travelled 48 gait passes and a total of 240 stimuli had been delivered.

In addition, the visual discrimination task was performed in a seated position as an ST-cognitive condition. In this case, the total number of stimuli amounted to 120 with no break between the stimuli. This condition lasted approximately 3.2 min. The other parameters were kept the same as in the DT walking conditions. The chair was placed in the middle of the walking lane, accounting for the same peripheral visual information as during the walking conditions.

A 2-minute rest interval was provided between conditions. During this period, the NASA-TLX was administered, with participants instructed to evaluate the preceding condition. After completion of all walking conditions, a dual-task strategy assessment was also conducted.

### Data streaming and synchronization

Functional testing was controlled using Unity3D (Unity Technologies, San Francisco, USA), which also linked basic demographic information to each participant’s measurement dataset. All functional measurements were streamed and temporally synchronized via the Lab Streaming Layer (Kothe et al., 2025). The synchronized data streams for this report included (1) full-body kinematics (Motion Workshop, Seattle, WA, USA; and VivePro, HTC, Taoyuan, TW), (2) HD-EEG recordings (CGX, Cognionics Inc., San Diego, USA), and (3) cognitive task performance data (VivePro, HTC, Taoyuan, TW; and Raspberry Pi, Raspberry Pi Foundation, Cambridge, UK).

### Kinematics acquisition and preprocessing

Full-body kinematics were recorded with the Shadow inertial motion capture system (Motion Workshop, Seattle, WA, USA), consisting of 17 inertial measurement units attached to the body segments with elastic straps. In addition to the 17 inertial sensors, the system includes a pair of pressure-sensor insoles, which were placed in the participants’ shoes and recorded synchronously with the inertial data. Each unit contains a three-axis accelerometer, gyroscope, and magnetometer; the manufacturer specifies a static and dynamic orientation accuracy of 0.5° and 2°, respectively, and an internal update rate of 1,000 Hz. Data were recorded at 100 Hz. The system was calibrated with a standing T-pose before recording each task condition. To prevent drift of the inertial sensors, the system was combined with the HTC Vive Pro tracking system (HTC, Taoyuan, Taiwan), which the Shadow system supports natively: a Vive tracker attached to the right thigh served as the positional reference and was tracked by four Vive Pro base stations surrounding the walking area. Data were preprocessed using custom MATLAB scripts (The MathWorks, Inc.). The insole pressure signals were used to extract gait events, specifically right heel strike (RHS), left toe-off (LTO), left heel strike (LHS), and right toe-off (RTO). All detected gait events were visually inspected, and false-positive detections were removed before the events were imported into the EEG data stream to calculate the gait-phase-related ERSP.

### EEG acquisition and analysis

EEG data were acquired using a wireless CGX Mobile 128-channel system (Cognionics Inc., San Diego, CA, USA) equipped with 128 active wet Ag/AgCl electrodes mounted in an elastic cap and arranged according to the 10–5 electrode placement system (Oostenveld & Praamstra, 2001). The reference electrode was positioned on the right mastoid and the ground electrode on the left mastoid. Prior to recording, electrode impedance was reduced below 20 kΩ for all channels. Signals were sampled at 500 Hz using a DC-coupled amplifier with a 131 Hz high cut-off frequency and digitized at 24-bit resolution.

Data preprocessing was conducted using custom MATLAB scripts (The MathWorks, Inc.) incorporating the EEGLAB (Delorme & Makeig, 2004) toolbox. Continuous resting-state and task-related recordings for each participant were concatenated into a single dataset, downsampled to 256 Hz, and high-pass filtered at 1 Hz. Line noise at 50 Hz was removed using the ZapLine method (de Cheveigné, 2020). Automatic detection of bad channels was performed using the Clean Rawdata plugin (FlatLineCriterion = 10 s; ChannelCriterion = 0.80; ChannelCriterionMaxBadTime = 0.5), followed by spherical spline interpolation of identified channels. Additional channels (particularly of high-frequency noise) were removed and interpolated after visual inspection. On average, a total of 17.0 ± 7.05 channels were interpolated per participant, with no significant group difference (*p* = .294). The data were subsequently re-referenced to the common average.

Time-domain inspection was then performed to manually reject samples contaminated by muscle artifacts or other major disturbances. The average duration of concatenated single-participant recordings used for subsequent analyses was 1820 ± 376 seconds, and the group averages did not differ (*p =* .092). Adaptive Mixture Independent Component Analysis (AMICA; Palmer et al., 2011) was applied (*max_iter* = 2000) with the data rank reduced by the number of interpolated channels plus one, accounting for average re-referencing. For each resulting independent component (IC), equivalent dipole models were estimated using the DIPFIT plugin with default parameters (Oostenveld & Oostendorp, 2002). ICs were automatically classified using the ICLabel plugin (Pion-Tonachini et al., 2019). Components labelled as “eye”, “muscle”, “line-noise”, “channel noise”, or “other” with a classification probability exceeding 30% were rejected. This procedure resulted in the removal of 59.0 ± 5.99 ICs per participant, with no significant group difference (*p* = .124). To enhance spatial resolution and specificity of the scalp-recorded EEG signal and to reduce the negative impact of volume conduction, we applied the Surface Laplacian (SL) algorithm (Carvalhaes & De Barros, 2015). The preprocessing pipeline was designed following current guidelines for the removal of movement-induced EEG artifacts (Gorjan et al., 2022).

ERSPs for gait-phases were normalized at the individual-participant and condition level prior to group-level analysis. Specifically, for each participant and experimental condition, time–frequency power estimates were scaled relative to the mean spectral power computed across the entire analysed epoch (gait cycle) of that same condition. This procedure yields a relative power measure reflecting proportional increases or decreases in oscillatory activity relative to the condition-specific mean expressed in decibels (dB). All statistical analyses were conducted on these normalized ERSP values. The time points of gait events within a gait cycle were aligned by time-warping single-trial spectrograms of each subject to fixed gait event positions along the normalized gait cycle axis determined by gait events of the participant with the shortest overall gait cycle. The pairs of adjacent gait events were fixed apart at the following relative distances of the gait cycle: RHS-LTO – 35%, LTO-LHS – 15%, LHS-LTO – 35%, and LTO-RHS – 15%. The approach for using the shortest overall gait cycle was used to avoid upsampling interpolation procedures. The average ERSP plots for each participant and each condition were generated at Fz, Cz, and Pz electrodes over the full time–frequency representation, including 25 frequency bins and 101 gait-cycle time points. Midline electrodes Fz, Cz, and Pz were selected a priori because they overlie the supplementary motor and premotor areas, the primary motor cortex, and the posterior parietal sensorimotor cortex, respectively, which are the regions most consistently implicated in gait-phase-related spectral modulation (Richer et al., 2024; Seeber et al., 2014), and because midline sites are less affected by neck and temporal muscle activity during walking.

Statistical inference used cluster-based nonparametric permutation testing (Cohen, 2014; Maris & Oostenveld, 2007), applied to the full time–frequency map at each electrode. Because the map contains 2,525 time–frequency bins and neighbouring bins are not independent, testing each bin separately would either produce many false positives or, after bin-wise Bonferroni correction, be overly conservative; effects were therefore evaluated at the level of clusters of adjacent bins. For the group comparison, the observed HC − PD difference at each bin was converted to a *z* value relative to a null distribution obtained from 1,000 random permutations of the group labels. Bins with |z| > 1.96 (< .05, two-tailed) were retained (thresholded z-map), adjacent retained bins were grouped into clusters, and clusters larger than the 95th percentile of the permutation distribution of the maximum cluster size were considered significant. Because the maximum is taken over the whole map, this controls the family-wise error rate across all bins. Condition effects (ST vs. DT; wide vs. narrow) were tested with the same procedure, using 1,000 random sign flips of the participant-wise condition-difference maps. Analyses were performed separately at Fz, Cz, and Pz. Interactions and simple effects were not investigated because of the sample size, and analyses of task and lane-width effects on spectral modulation were exploratory.

### Statistical Analysis of Behavioural Data

Statistical analyses were performed using SPSS software version 28.0 (IBM, Chicago, IL) using a repeated measures ANOVA (rmANOVA) design. Gait analyses in terms of mean and variability (SD) values were assessed for the following outcome measures: gait speed [m/s]; double support time ([s], time when both feet have contact with the ground); swing phase time ([s], time from toe-off to heel strike of the same foot, i.e., when the foot is not in contact with the ground); and stride time ([s], time from RHS to RHS, and LHS to LHS). Gait outcome measures as well as NASA-TLX overall score were subjected to a 2 (*group*: healthy vs. PD) x 2 (*task*: ST vs DT) x 2 (*width:* wide vs. narrow) mixed between-within rmANOVA design. Stepping errors are reported descriptively. For the cognitive visual discrimination task, we assessed reaction times (RT) for the correct responses [ms] and error rates (sum of incorrect responses, responses outside the response window, and misses). Cognitive outcome measures were subjected to a 2 (*group*: healthy vs. PD) x 3 (*condition:* wide vs. narrow vs. seated) x 2 (*laterality:* ipsi vs. contra) mixed between-within rmANOVA design. In the event of a significant interaction, simple effects were examined. The alpha level was maintained at 0.05. All models included all main effects and interactions and were estimated with Type III sums of squares. As planned in the protocol, normality was assessed with Shapiro–Wilk tests, homogeneity of variances with Levene’s test, and sphericity with Mauchly’s test; Greenhouse–Geisser correction was applied where sphericity was violated (error rates, three-level condition factor). Mean gait outcomes and reaction times were normally distributed. Some cells of the gait-variability measures, error rates, and NASA-TLX scores deviated from normality, and variances of mean swing time differed between groups. Given the near-equal group sizes, the mixed ANOVA was considered robust to these deviations, and results for these outcomes are interpreted with caution. Because several gait outcomes were tested without correction for multiple comparisons, these analyses are considered exploratory; 95% confidence intervals (CIs) are reported for the differences underlying significant main effects, and effects with *p* values close to .05 are interpreted as tentative. Effect sizes are presented as adjusted partial eta squared (adj; Mordkoff, 2019).

## RESULTS

### Behavioural outcomes: Gait analysis

The participant-level mean and variability values of the gait speed (m/s), stride time (s), swing phase time (s), and double support time (s) were subjected to a mixed 2 x 2 x 2 rmANOVA. Significant results are discussed below and presented in Figure 2; all results are available in Supplementary Tables S1 and S2.

**Figure 2.**
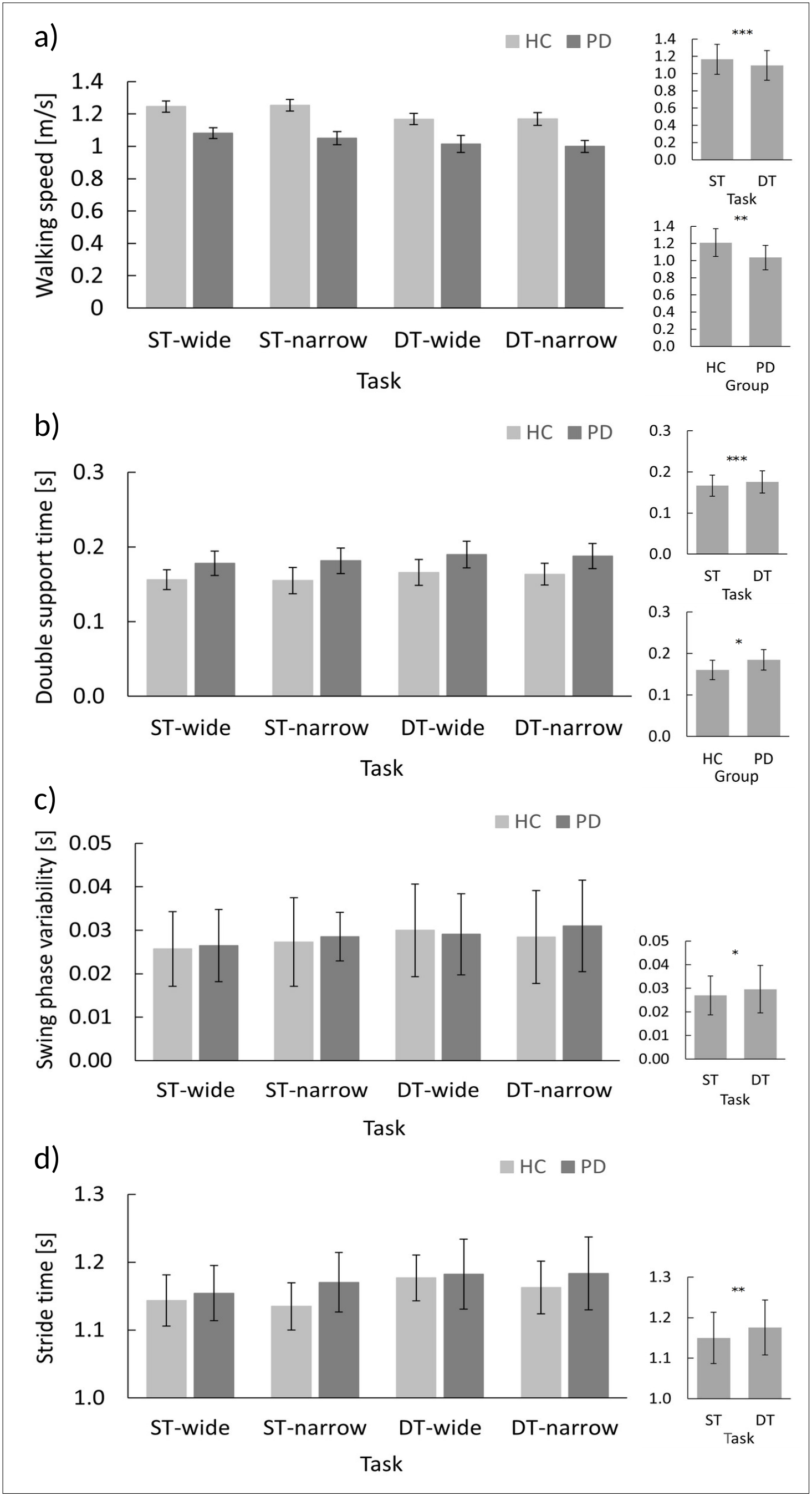
Gait-related outcome measures (left) separated by all groups and conditions, and (right) plots of main effects. Presented are the mean (a) self-selected walking speed, (b) double support time, (c) swing phase variability, and (d) stride time. Vertical lines denote standard error (SE). Abbreviation: ST – single-task, DT – dual-task, wide – 80 cm lane, narrow – 40 cm lane, PD – People with Parkinson’s Disease, HC – Healthy controls, ∗*p* < .05. ∗∗*p* < .01, ∗∗∗ *p* < .001.

For **mean gait speed** (Figure 2a), the rmANOVA revealed a main effect of ***task*** (*F*(1,22) = 35.36, *p* < .001, adj = .599), indicating slower walking speed in the DT (*M* = 1.087, *SE* = .032) compared to the ST (*M* = 1.157, *SE* = .030) condition (difference = 0.07 m/s, 95% CI [0.05, 0.10]), and a main effect of ***group*** (*F*(1,22) = 8.13, *p =* .009, adj = .237), pointing to slower speed in PD (*M* = 1.035, *SE* = .045) compared to HC (*M* = 1.209, *SE* = .041; difference = 0.17 m/s, 95% CI [0.05, 0.30]). Additionally, the **gait speed variability** showed a significant ***task*width*group*** interaction (*F*(1,22) = 4.43, *p =* .047, adj = .130), which suggested that gait speed varied more (*p* = .027) in the narrow lane (*M* = .041, *SE* =.004) as compared to the wide lane (*M* = .034, *SE* =.003) but only in the PD group performing the ST condition.

Similarly, the rmANOVA for the mean **double support time** (Figure 2b) showed a main effect of ***task*** (*F*(1,22) = 20.71, *p* < .001, adj = .461), indicating longer times in DT (*M* = .177, *SE* = .005) compared to the ST (*M* = .168, *SE* = .005; difference = 0.009 s, 95% CI [0.005, 0.013]), and a main effect of ***group*** (*F*(1,22) = 6.63, *p =* .017, adj = .197), signifying longer times in PD (*M* = .184, *SE* =.007) compared to HC (*M* = .160, *SE* = .006; difference = 0.024 s, 95% CI [0.005, 0.044]).

The mean **Swing phase time** showed a significant ***width*\**group*** interaction (*F*(1,22) = 4.31, *p =* .050, adj = .126), but simple effects revealed no significant differences (all *p* > .1) at any level and post hoc tests did not survive the Bonferroni corrections. In terms of **variability**, the **Swing phase time** (Figure 2c) showed a main effect of ***task*** (*F*(1,22) = 7.17, *p =* .014, adj = .211), pointing to greater variability in the DT (*M* = .030, *SE* = .002) as compared to the ST (*M* = .027, *SE* = .001; difference = 0.003 s, 95% CI [0.001, 0.005]).

The rmANOVA for mean **Stride time** (Figure 2d) showed a main effect of ***task*** (*F*(1,22) = 10.15, *p =* .004, adj = .285), indicating longer stride time for DT (*M* = 1.176, *SE* = .014) compared to ST (*M* = 1.151, *SE* = .013; difference = 0.026 s, 95% CI [0.009, 0.042]), and a significant ***width*\**group*** interaction (*F*(1,22) = 4.67, *p =* .042, adj = .138); however, pairwise comparisons showed only a trend (*p* = .083) for the HC group having longer stride times in the wide lane (*M* = 1.160, *SE* =.018) as compared to the narrow lane (*M* = 1.149, *SE* =.017).

### Behavioural outcomes: Cognitive task RTs and error rates, subjective workload, and stepping errors

One participant with PD had no data for the seated ST-visual condition; the cognitive analyses therefore included 10 participants with PD (*F*(1, 21)). The rmANOVA for the cognitive task performance revealed a main effect of ***laterality*** for both RT (*F*(1,21) = 18.01, *p <* .001, adj = .436), and error rates *F*(1,21) = 11.56, *p* = .003, adj = .324), indicating that ipsilateral responses were faster (ipsilateral: *M* = 492, *SE* = 12; contralateral: *M* = 530, *SE* = 11; difference = 38 ms, 95% CI [19, 56]) and less prone to errors (ipsilateral: *M* = 7.4, *SE* = 1.3; contralateral: *M* = 14.4, *SE* = 1.8; difference = 7.1 percentage points, 95% CI [2.7, 11.4]) compared to contralateral. All results are available in Supplementary Tables S3 and S4.

The subjective workload as recorded by NASA-TLX mean score across groups and conditions revealed a main effect of ***task*** (*F*(1,22) = 41.08, *p <* .001, adj = .635), indicating greater subjective workload in the DT (*M* = 7.74, *SE* = .70) as opposed to the ST (*M* = 3.81, *SE* = .59; difference = 3.93, 95% CI [2.66, 5.20]) condition. All results are available in Supplementary Tables S5 and S6.

Overstepping the lane’s boundaries, resulting in stepping errors, only occurred in the narrow lane for both HC and PD, while walking in the wide lane resulted in no stepping errors. Table 2 displays the number of participants’ stepping errors and the number of error occurrences for each participant. For PD, participants producing stepping errors in the ST condition also made the errors in the DT condition, while for the HC, this was not the case.

**Table 2.** The number of participants exhibiting stepping errors and the number of error occurrences.

|  | **ST-narrow** |  | **DT-narrow** |  |
|  | **People** | **Occurrences** | **People** | **Occurrences** |
|---|---|---|---|---|
| **HC** | 1 | 7 | 4 | 4, 5, 1, 1 |
| **PD** | 4 | 1, 4, 3, 31 | 5 | 11, 4, 12, 7, 28 |

Abbreviation: ST – single-task, DT – dual-task, narrow – 40 cm lane.

The most prominent result of the dual-task strategy assessment presented in Table 3 shows that all participants focused more on the visual task than on the walking, with a minority trying to focus equally on both tasks. The majority of HC and over half of the PD group reported being annoyed by mistakes made in the visual task. Some reported walking more slowly with a visual task, but only a few reported feeling insecure.

**Table 3.** Descriptive results of the dual-task strategy assessment separated by group.

| **Dual-task strategy questions** | **Number of HC answering “YES” /13** | **Number of PD answering “YES” /11** |
|---|---|---|
| 1. Did you feel insecure while walking in the wide lane with the addition of the visual task? | 1 | 2 |
| 2. Did you feel insecure while walking in the narrow lane with the addition of the visual task? | 3 | 3 |
| 3. I was annoyed by the mistakes I made in the visual task. | 11 | 6 |
| 4. Did you concentrate more on the visual task compared to gait performance? | 13 | 11 |
| 5. Did you try to allocate attention equally to the walking and the visual task? | 4 | 3 |
| 6. Was your preferred walking speed slower while walking with a visual task? | 5 | 6 |

Abbreviation: HC – healthy controls, PD – people with Parkinson’s Disease.

### Neurophysiological measure: Gait-phase-related spectral modulation

Between-group comparisons of the full time–frequency maps revealed several clusters of uncorrected differences across recording sites, indicating weaker synchronization and desynchronization cycles in PD than in HC (Figure 3, thresholded z-maps). Two of these clusters survived cluster-based correction for multiple comparisons; both reflected weaker desynchronization during the swing phase in PD than in HC, at Fz and Cz (Figure 3, black contours).

**Figure 3.**
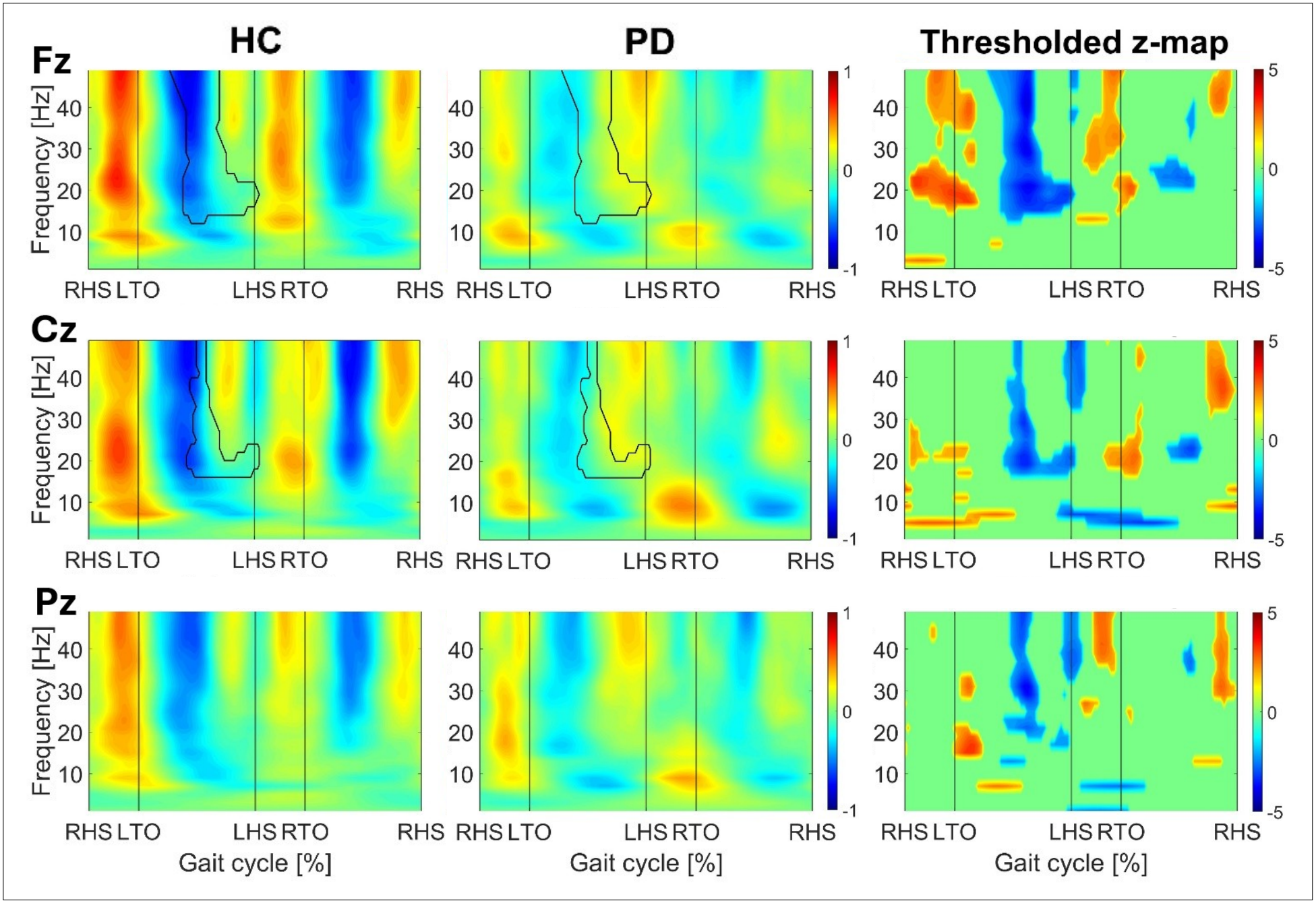
Group-averaged gait-phase-related spectral modulation at (top) Fz, (middle) Cz, and (bottom) Pz. Amplitude modulation relative to the gait cycle mean activities for (left) HC and (middle) PD groups; colormaps (expressed in dB) represent activity in log spectral ratios with synchronization and desynchronization in red and blue, respectively. Vertical lines denote gait events. (right) The thresholded z-map showing significant (*p* < 0.05, red and blue) and non-significant (*p* > 0.05, green) differences between the groups, while black contours mark the cluster-corrected significant group differences. Abbreviation: HC – healthy controls, PD – people with Parkinson’s Disease, RHS – right heel strike, LTO – left toe off, LHS – left heel strike, RTO – right toe off.

Within-participant comparisons of ST vs. DT and of wide vs. narrow lanes also showed clusters of uncorrected differences, but none of them survived cluster-based correction (Figure 4).

**Figure 4.**
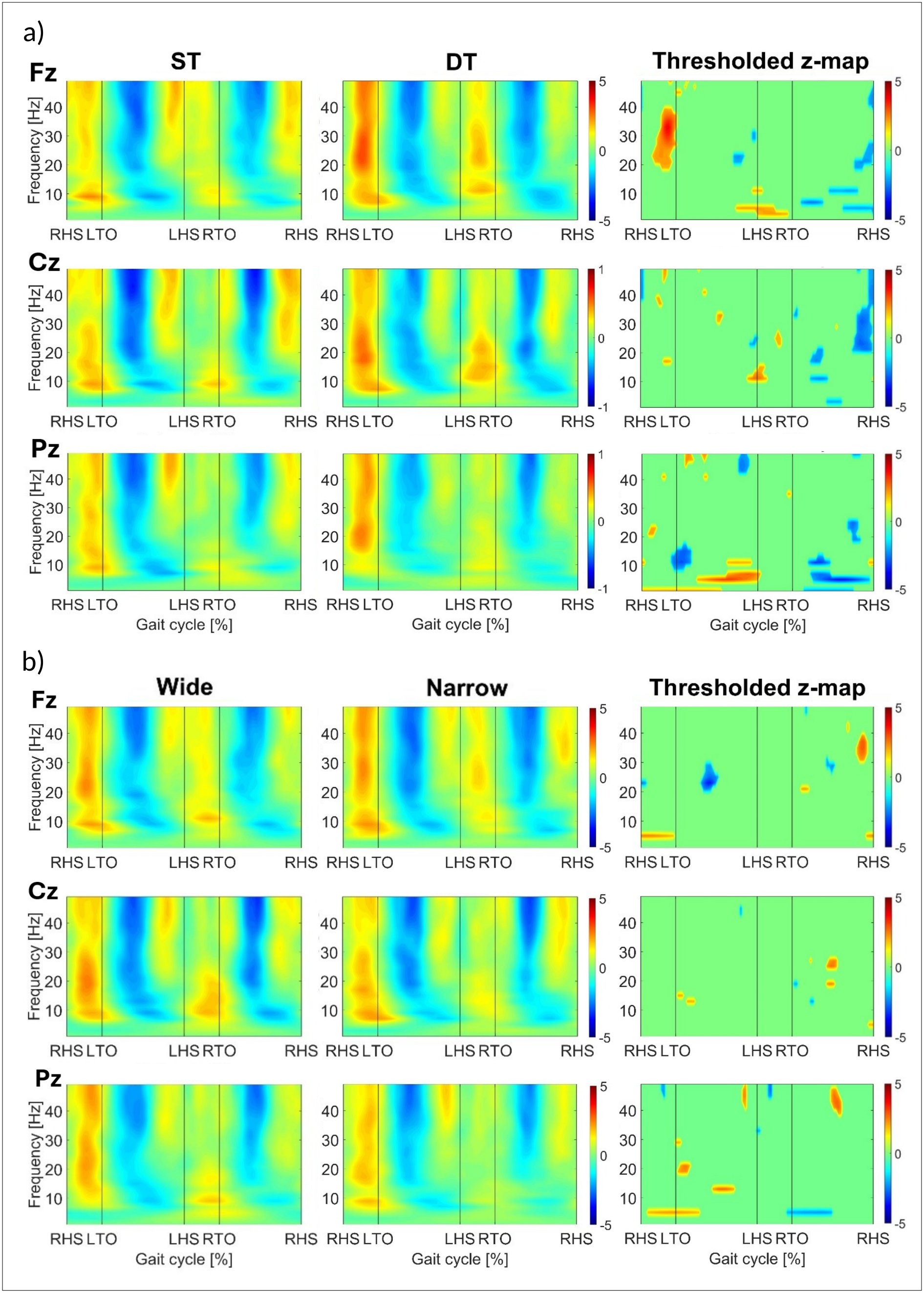
Condition-averaged gait-phase-related spectral modulation for (a) ST vs. DT and (b) Wide vs. Narrow lanes (lower panel). For each comparison, ERSP plots are shown at (top) Fz, (middle) Cz, and (bottom) Pz, with amplitude modulation relative to the gait cycle mean activity expressed in dB (synchronization and desynchronization in red and blue, respectively). Vertical lines denote gait events. (right) The thresholded z-map showing significant (*p* < 0.05, red and blue) and non-significant (*p* > 0.05, green) differences between the conditions. Abbreviation: ST - single-task, DT – dual-task, PD – people with Parkinson’s Disease, RHS – right heel strike, LTO – left toe off, LHS – left heel strike, RTO – right toe off.

## DISCUSSION

Cognitive–motor interference during walking emerges early in PD and contributes to gait instability and falls, yet its cortical correlates have mostly been studied in stationary or treadmill settings or in later disease stages. Whether gait-phase-related cortical oscillations are already altered in early PD during overground walking, and whether they are modulated by cognitive load and environmental constraints, had not been examined. Addressing this gap is necessary for understanding how cortical gait control changes early in the disease.

This study investigated how cognitive–motor interference and environmental constraints jointly affect locomotor control in individuals with PD compared to healthy adults. We examined the effects of group (PD vs. HC), task condition (ST walking vs. DT walking with a concurrent visual discrimination task), and walking lane width (wide vs. narrow) on behavioural and neurophysiological outcomes. To our knowledge, this was the first study to systematically manipulate motor, cognitive, and environmental factors to investigate the cortical underpinnings resembling real-world overground walking in people with PD.

With respect to our hypotheses, the first hypothesis was partially supported: participants with PD walked more slowly and with longer double-support times than HC, but group differences were not consistently amplified by the DT or by the narrow lane, and cognitive task performance did not differ between groups. The second hypothesis was supported in that gait-phase-related spectral modulation differed between groups; however, contrary to the beta hypersynchrony anticipated in the study protocol (Marusic et al., 2023), participants with PD showed attenuated, rather than exaggerated, gait-phase-related modulation in the beta band and, in exploratory analyses, the low-gamma band.

In summary, at the behavioural level, we observed that DT walking compared to ST walking was associated with a clear deterioration of gait performance, reflected in slower gait speed, longer stride time, longer double support time, and greater swing phase variability. These results are consistent with a substantial body of literature demonstrating that cognitive–motor DT negatively affects gait parameters (Mustafovska et al., 2025; Smith et al., 2017; Wollesen et al., 2021). In parallel, individuals with PD exhibited similarly impaired gait dynamics relative to HC, characterized by slower walking speed and longer double support time, which is well documented in meta-analytic evidence (Bonacina et al., 2024; Zanardi et al., 2021).

These alterations are widely interpreted as reflecting both compensatory adaptations aimed at maintaining stability and disease-specific motor deficits. Gait speed has been widely used to classify individuals into clinically meaningful subgroups, with “slow walkers” (roughly < 1m/s) representing a high-risk phenotype characterized by impaired mobility and increased fall risk (Verghese et al., 2009; Verghese & Ayers, 2021). Additionally, the prolongation of double support time likely reflects a more conservative gait strategy (Zanardi et al., 2021). Indeed, slowing down and increasing time spent in double support have been proposed as protective responses to increased task demands or instability, allowing individuals to enhance balance control by maximizing periods of bilateral ground contact (Al-Yahya et al., 2011; Hollman et al., 2007). Moreover, DT-related gait impairments have been associated with increased fall risk and reduced functional mobility in PD, highlighting their clinical relevance (Kelly et al., 2012; Raffegeau et al., 2019).

Together, the present findings reinforce the notion that both cognitive load and disease-related motor impairments shift gait toward a more cautious and stability-oriented pattern, likely reflecting an adaptive response to compromised sensorimotor control and reduced balance confidence.

In the simple visual colour discrimination task, we observed that responses were faster and more accurate when the stimulus and the required response occurred on the same side (ipsilateral) than when they were presented on opposite sides (contralateral). These findings are consistent with a large body of work on spatial stimulus–response compatibility (Hommel, 2011; Proctor & Van Zandt, 2018), and demonstrate that the ipsilateral advantage in speed and accuracy reflects a fundamental property of sensorimotor integration in humans.

Surprisingly, however, cognitive task-related RTs and error rates did not vary relative to the participants’ group or ST vs. DT condition. As recently recognized by Johansson et al. (2021), the investigated effects of DT on cognitive outcomes remain sparse in the literature on PD, although they could predict motor impairments better than gait DT performance itself (Fuller et al., 2013). Some studies, nevertheless, report that cognitive–motor DT is expected to exacerbate cognitive vulnerabilities in PD (Lin et al., 2023; Salazar et al., 2017) while others reveal minimal or no detrimental effects on cognition under cognitive–motor DT (Penko et al., 2018; Smulders et al., 2012). Evidence obtained in this study, viewed through the lens of a clear prioritization of the cognitive over the motor task assessed by the dual-task strategy questionnaire, indicates that all participants directed their conscious attention more towards the cognitive task than the walking. The fact that these were people with early-stage PD with mild (to moderate) motor symptoms, assessed in the ON state, could account for the lack of motor-related interference effects on cognition under DT. It should also be noted that a simple visual discrimination task might interfere with neural generators involved in motor planning and execution less so than tasks that require high-level executive control, such as the Stroop task (Peskar et al., 2023).

Finally, we investigated neurophysiological signatures of motor control using the gait-phase-related spectral modulation approach under cognitive–motor DT and path width constraints in people with PD and HC. We observed a clear group effect, with participants with PD showing attenuated gait-phase-related spectral modulation compared to HCs. This reduction was evident mainly across clusters in the beta (∼ 18 – 30 Hz) and low gamma (31 – 49 Hz) range, indicating a generally weakened synchronization–desynchronization pattern across the gait cycle, with the most robust effects localized at Cz and Fz, revealing reduced desynchronization during the swing phase in PD.

Cortical oscillations are systematically modulated in relation to gait phases, reflecting the dynamic coordination of sensorimotor processes during walking (Richer et al., 2024; Zhao et al., 2022). In healthy individuals, the current evidence converges on increased synchronization during double support and increased desynchronization during the swing phases, however, distinguishing between cortical electrical activity involved in the control of locomotion and that associated with processing sensory feedback arising from the locomotive events remains challenging using such experimental designs (Richer et al., 2024). The studies on upper limb movements teach us that the motor cortex desynchronizes before movement initiation and synchronizes after movement completion, contralaterally to the moving limb (Neuper et al., 2006; Pfurtscheller & Lopes Da Silva, 1999). Walking, however, requires coordination of all four limbs and involves a large number of active muscles working in an orchestrated rhythmic fashion (Winter, 1995). For this reason, relating sensorimotor (de)synchronization cycles to gait phases on the basis of a presumed direct muscle control mechanism is likely inappropriate. Instead, a recent review proposes a framework for understanding the gait-phase-related (de)synchronization cycles, particularly in the beta band, according to the afferent feedback from the gait events (Richer et al., 2024). The stepping pattern, both at spinal and cortical levels, is most strongly informed by the cutaneous and proprioceptive sensory feedback (Lam & Pearson, 2002). The strong influence of proprioceptive input at the cortical level is also confirmed by studies using passive robotic stepping in healthy individuals, where similar but weaker beta fluctuations compared to active stepping were observed (Wagner et al., 2012). The diminished modulation observed in PD, therefore, suggests a disruption in the temporal organization of cortical control during locomotion, particularly arising from the afferent feedback. This interpretation aligns with recent integrative models proposing that gait and balance impairments in PD arise from deficient multisensory integration across proprioceptive, vestibular, and visual modalities (Roytman et al., 2025).

A growing body of electrophysiological evidence indicates that proprioceptive processing is disrupted in PD, particularly in the beta frequency band (∼13–30 Hz), which is critically involved in sensorimotor integration, and arguably contributes to the motor manifestation of the disease. For example, passive proprioceptive stimulation in PD in both ON and OFF states, compared to HCs, elicited beta event-related desynchronization (ERD) during movement, but showed diminished, almost non-existent, beta rebound after movement, suggesting reduced cortical responsiveness to afferent input (Vinding et al., 2019). During a voluntary finger tap task, HC showed pronounced beta desynchronization during movement preparation and execution, followed by marked beta synchronization upon movement termination, while the unmedicated people with PD showed all these response amplitudes significantly reduced (Heinrichs-Graham et al., 2014). Similarly, deficient sensory-evoked beta synchronization in people with PD compared to HCs was found in an EEG study examining responses to active movement, passive movement, and electrical peripheral nerve stimulation, with Levodopa partially improving results during active movement alone, reflecting impaired integration of proprioceptive signals at the cortical level (Degardin et al., 2009). These alterations demonstrate that in PD, proprioceptive information reaches the cortex but is processed abnormally, resulting in attenuated sensorimotor beta oscillatory responses that are critical for movement feedback and fine-tuning.

Beyond isolated limb movements, mobile EEG investigations during overground walking reveal that PD is associated with disrupted gait-phase-related cortical modulation. In healthy individuals, the alternating (de)synchronization cycles of sensorimotor beta activity while walking reflect the cyclical integration of proprioceptive and cutaneous feedback with motor output (Richer et al., 2024). However, in PD, Guo et al. (2024) recently demonstrated attenuated fluctuation amplitude in the alpha and low beta frequency bands over the central regions, as well as weaker coupling to the gait cycle compared to HCs. Our findings are consistent with theirs, demonstrating a general attenuation of beta and, in our case, also low-gamma oscillatory fluctuations coupled to the gait cycle in individuals with PD compared to HCs. Gait-phase-related spectral modulation may serve as a candidate electrophysiological marker of cortical gait control, reflecting the capacity for movement regulation, postural adjustment, and sensorimotor integration during walking. Consistent with this interpretation, these functions are markedly impaired in individuals with PD (Guo et al., 2024). Complementary evidence from resting-state EEG studies indicates that beta-gamma phase-amplitude coupling is itself a promising non-invasive marker for PD, further supporting the clinical relevance of oscillatory disturbances in these frequency bands (Hodnik et al., 2024). Importantly, our results suggest that these attenuated gait-phase-related electrocortical fluctuations are already evident at early stages of PD, in mostly medicated people. Specifically, our cohort comprised individuals within five years of diagnosis and restricted to Hoehn and Yahr stages 1–2, indicating that such abnormalities emerge despite relatively mild clinical presentation and ongoing dopaminergic treatment. In contrast, the sample reported by Guo et al. (2024) included people with a longer and more variable PD duration (mean 4.67 ± 4.01 years) and greater clinical severity (Hoehn and Yahr stages 2–3). Moreover, the effects of attenuated fluctuations are unlikely to be attributed to differences in self-selected gait speed; if anything, such differences would be expected to further increase the observed group effects, as attenuation of gait-phase-related fluctuations has been associated with faster walking (recorded here in HCs), rather than slower walking (recorded in participants with PD) (Nordin et al., 2020).

Finally, comparisons between gait-phase-related spectral modulation in ST and DT conditions, as well as lane width conditions, did not yield significant effects after correction. This may reflect the limited sensitivity of the paradigm to condition-specific differences, or the possibility that participants adopted compensatory strategies that reduced measurable neural effects.

## LIMITATIONS & FUTURE PERSPECTIVE

Several limitations should be considered when interpreting these findings. First, the final sample (11 participants with PD and 13 HC) was smaller than planned (*N* = 42), mainly because of technical failures of the multimodal recording set-up, which reduced statistical power. Moreover, the gait analyses were not corrected for multiple outcomes; findings with *p* values close to .05 should therefore be regarded as tentative and exploratory. Because the exclusions were equipment-related, selection bias is unlikely but cannot be fully excluded. To minimize false-positive findings, every detected gait event was visually inspected and false detections were removed before gait-phase segmentation, and the EEG analyses relied on cluster-based permutation statistics with family-wise error control.

Second, the PD group was clinically heterogeneous. Participants were not stratified by motor phenotype, although tremor-dominant and postural instability/gait difficulty phenotypes differ in gait and cognitive characteristics (Chien et al., 2026) ; inclusion was, however, largely restricted to akinetic-rigid or mixed phenotypes. DaTSCAN was not available for all participants, and 10 of the 11 participants were tested on dopaminergic medication, which modulates cortical beta activity, so group differences may not generalize to the unmedicated state. Education and SPPB scores also differed between groups; SPPB was not used as a covariate because group differences in physical performance are inherent to the disease, and adjusting for them would remove variance attributable to PD itself (Miller & Chapman, 2001).

Third, the relatively simple visual discrimination task may have been insufficient to elicit strong cognitive–motor interference in early-stage PD. In addition, despite ICA-based artifact removal and surface Laplacian filtering, gamma-band activity recorded during walking remains susceptible to residual muscle and movement artifacts, so the low-gamma findings should be interpreted with caution. Finally, the cross-sectional design does not allow conclusions about disease progression or about the diagnostic or prognostic value of the observed EEG changes.

Future studies should record larger samples, employ more demanding cognitive paradigms, longitudinal designs, and ecologically valid walking environments (Mustafovska et al., 2025) to better capture condition-specific effects and compensatory mechanisms. Integrating multimodal approaches (e.g., mobile EEG with kinematics and clinical outcomes) and examining responsiveness to interventions such as dopaminergic therapy or neurorehabilitation (Müller et al., 2019) will be critical for translating these findings into clinically actionable frameworks. Additionally, the use of perturbations that selectively alter sensory feedback during gait could offer further insights into the relative contributions of sensory input and cortical motor output during overground walking in PD.

## CONCLUSION

In conclusion, this study’s results indicated that both cognitive–motor interference and PD were associated with a shift toward a slower, more stability-oriented gait, while leaving cognitive task performance relatively preserved, likely reflecting a prioritization of cognitive resources in early-stage PD. At the neural level, the attenuation of gait-phase-related beta and low-gamma modulation in PD suggests disrupted sensorimotor integration and impaired temporal coordination of cortical control during walking, evident even at early disease stages.

Taken together, these findings suggest that alterations in cortical gait dynamics could be explored as early markers of altered locomotor control that complement behavioural measures. Whether gait-phase-related neural signatures could serve as biomarkers of disease progression, for patient stratification, or for treatment monitoring remains to be tested in larger longitudinal studies.

## ACKNOWLEDGEMENTS

We would like to thank all the participants for their collaboration and the entire team involved in the study protocol preparation (https://open-research-europe.ec.europa.eu/articles/3-58). We also acknowledge Milos Kalc for the help with data collection.

## ETHICS APPROVAL

The study was approved by the Institutional Review Board of Trieste University Hospital – ASUGI, Trieste, Italy (ASUGI protocol no. 106/2021), and was conducted in accordance with the 1964 Declaration of Helsinki and Good Clinical Practice guidelines.

## CONSENT TO PARTICIPATE

Written informed consent was obtained from all participants prior to inclusion.

## CONSENT FOR PUBLICATION

Not applicable.

## DATA AVAILABILITY STATEMENT

The datasets used for the present study will be made available from the corresponding author upon reasonable request.

## CODE AVAILABILITY

The custom MATLAB scripts used for preprocessing and analysis are available from the corresponding author upon reasonable request.

## AUTHOR CONTRIBUTIONS

MP, AM, AW, PM, BW, KG, and UM conceptualized and designed the study protocol. MP and PM collected the data. AM and NO supported data analysis by developing and customizing signal-processing pipeline scripts. MP curated and analysed the data and wrote the original draft. PM, UM, and KG acquired the funding and provided continuous supervision. All authors read, critically revised, and approved the final version of the manuscript for submission.

## OPEN PRACTICES STATEMENT

The study was preregistered at ClinicalTrials.gov (NCT05477654; registered July 26, 2022), and the study protocol, including the planned analyses, was published in Open Research Europe (Marusic et al., 2023). Deviations from the protocol are described in the Methods. The data and analysis code are available from the corresponding author upon reasonable request.

