## Supplementary_Materials for "Attenuated gait-phase-related spectral dynamics in early Parkinson’s disease"

Contents: Supplementary Tables S1–S7 and Supplementary Figure S1.

***Table S1*** Mixed between-within ANOVA results for the behavioural gait-related outcome measures.

| Measure | Parameter | Factor | F (1, 22) | *p* | adj |
| --- | --- | --- | --- | --- | --- |
| Gait speed | Mean (M) | Group | 8.133 | **.009** | **.237** |
| | | Task | 35.36 | **<.001** | **.599** |
| | | Width | .784 | .386 | -.009 |
| | | G*T | .733 | .401 | -.012 |
| | | G*W | 2.011 | .170 | .042 |
| | | T*W | .16 | .693 | -.038 |
| | | G*T*W | .874 | .360 | -.006 |
| | Variability (SD) | Group | .063 | .805 | -.042 |
| | | Task | .028 | .869 | -.044 |
| | | Width | 2.209 | .151 | .050 |
| | | G*T | .016 | .899 | -.045 |
| | | G*W | .015 | .903 | -.045 |
| | | T*W | 1.064 | .314 | .003 |
| | | G*T*W | 4.426 | **.047** | **.130** |
| Double support | Mean (M) | Group | 6.628 | **.017** | **.197** |
| | | Task | 20.71 | **<.001** | **.461** |
| | | Width | .063 | .804 | -.042 |
| | | G*T | .002 | .968 | -.045 |
| | | G*W | .371 | .549 | -.028 |
| | | T*W | 1.762 | .198 | .032 |
| | | G*T*W | .675 | .420 | -.014 |
| | Variability (SD) | Group | .45 | .510 | -.025 |
| | | Task | 2.011 | .170 | .042 |
| | | Width | .426 | .520 | -.026 |
| | | G*T | .008 | .929 | -.045 |
| | | G*W | .948 | .341 | -.002 |
| | | T*W | 1.451 | .241 | .019 |
| | | G*T*W | .447 | .511 | -.025 |
| Swing phase | Mean (M) | Group | 1.426 | .245 | .018 |
| | | Task | .96 | .338 | -.002 |
| | | Width | .001 | .979 | -.045 |
| | | G*T | .641 | .432 | -.016 |
| | | G*W | 4.312 | **.050** | **.126** |
| | | T*W | .313 | .581 | -.031 |
| | | G*T*W | .073 | .790 | -.042 |
| | Variability (SD) | Group | .082 | .777 | -.042 |
| | | Task | 7.169 | **.014** | **.211** |
| | | Width | .818 | .376 | -.008 |
| | | G*T | .009 | .926 | -.045 |
| | | G*W | .757 | .394 | -.011 |
| | | T*W | .259 | .616 | -.033 |
| | | G*T*W | .206 | .655 | -.036 |
| Stride time | Mean (M) | Group | .505 | .485 | -.022 |
| | | Task | 10.15 | **.004** | **.285** |
| | | Width | .089 | .768 | -.041 |
| | | G*T | .4 | .534 | -.027 |
| | | G*W | 4.673 | **.042** | **.138** |
| | | T*W | 1.603 | .219 | .026 |
| | | G*T*W | .358 | .556 | -.029 |
| | Variability (SD) | Group | 2.851 | .105 | .074 |
| | | Task | 2.748 | .112 | .071 |

| | | | | | |
|---|---|---|---|---|---|
| | | Width | .488 | .492 | -.023 |
| | | G*T | 2.627 | .119 | .066 |
| | | G*W | .083 | .776 | -.042 |
| | | T*W | .395 | .536 | -.027 |
| | | G*T*W | .712 | .408 | -.013 |

Abbreviation: G*T – group*task interaction, G*W – group*width interaction, T*W – task*width interaction, G*T*W – group*task*width interaction, *adj* – adjusted partial eta squared.

***Table S2*** Descriptive data for behavioural gait-related outcome measures separated by groups and task conditions.

| Measure | Parameter | Task condition | HC: M (± SD) | PD: M (± SD) |
|---|---|---|---|---|
| Gait speed [m/s] | Mean | ST-wide | 1.245 (± 0.181) | 1.081 (± 0.128) |
| | | ST-narrow | 1.254 (± 0.138) | 1.050 (± 0.154) |
| | | DT-wide | 1.168 (± 0.172) | 1.011 (± 0.140) |
| | | DT-narrow | 1.169 (± 0.154) | 0.999 (± 0.154) |
| | Variability | ST-wide | 0.035 (± 0.012) | 0.034 (± 0.007) |
| | | ST-narrow | 0.037 (± 0.016) | 0.041 (± 0.011) |
| | | DT-wide | 0.035 (± 0.016) | 0.038 (± 0.014) |
| | | DT-narrow | 0.039 (± 0.014) | 0.037 (± 0.013) |
| Double support [s] | Mean | ST-wide | 0.156 (± 0.025) | 0.178 (± 0.019) |
| | | ST-narrow | 0.155 (± 0.023) | 0.181 (± 0.025) |
| | | DT-wide | 0.166 (± 0.025) | 0.190 (± 0.027) |
| | | DT-narrow | 0.164 (± 0.021) | 0.188 (± 0.028) |
| | Variability | ST-wide | 0.013 (± 0.003) | 0.016 (± 0.002) |
| | | ST-narrow | 0.018 (± 0.013) | 0.017 (± 0.002) |
| | | DT-wide | 0.018 (± 0.013) | 0.018 (± 0.003) |
| | | DT-narrow | 0.014 (± 0.003) | 0.017 (± 0.003) |
| Swing phase [s] | Mean | ST-wide | 0.419 (± 0.038) | 0.403 (± 0.020) |
| | | ST-narrow | 0.416 (± 0.038) | 0.407 (± 0.026) |
| | | DT-wide | 0.425 (± 0.043) | 0.403 (± 0.02) |
| | | DT-narrow | 0.421 (± 0.042) | 0.407 (± 0.019) |
| | Variability | ST-wide | 0.026 (± 0.009) | 0.026 (± 0.008) |
| | | ST-narrow | 0.027 (± 0.010) | 0.029 (± 0.006) |
| | | DT-wide | 0.030 (± 0.011) | 0.029 (± 0.009) |
| | | DT-narrow | 0.028 (± 0.011) | 0.031 (± 0.011) |
| Stride time [s] | Mean | ST-wide | 1.144 (± 0.076) | 1.154 (± 0.048) |
| | | ST-narrow | 1.135 (± 0.065) | 1.170 (± 0.062) |
| | | DT-wide | 1.177 (± 0.078) | 1.182 (± 0.063) |
| | | DT-narrow | 1.163 (± 0.075) | 1.183 (± 0.058) |
| | Variability | ST-wide | 0.038 (± 0.015) | 0.041 (± 0.024) |
| | | ST-narrow | 0.035 (± 0.017) | 0.044 (± 0.014) |
| | | DT-wide | 0.034 (± 0.016) | 0.051 (± 0.026) |
| | | DT-narrow | 0.039 (± 0.017) | 0.054 (± 0.030) |

Abbreviation: ST – single task, DT – dual task, wide – 80 cm lane, narrow – 40 cm lane, HC – healthy controls, PD – people with Parkinson’s disease.

***Table S3*** Mixed between-within ANOVA results for the behavioural cognitive-related outcome measures.

| **Measure** | **Factor** | $df_1, df_2$ | **F** | ***p*** | | **adj** |
|---|---|---|---|---|---|---|
| Reaction time | Group | 1, 21 | .010 | .923 | | -.047 |
| | Task | 2, 42 | .165 | .849 | | -.039 |
| | Laterality | 1, 21 | 18.005 | **<.001** | | **.436** |
| | G*T | 2, 42 | 1.697 | .195 | | .031 |
| | G*L | 1, 21 | .597 | .448 | | -.019 |
| | T*L | 2, 42 | 1.535 | .227 | | .024 |
| | G*T*L | 2, 42 | .296 | .745 | | -.033 |
| Error rates | Group | 1, 21 | .420 | .524 | | -.027 |
| | Task | 1.53, 32.08 | .344 | .654 | (GG) | -.031 |
| | Laterality | 1, 21 | 11.559 | **.003** | | **.324** |
| | G*T | 1.53, 32.08 | .335 | .660 | (GG) | -.031 |
| | G*L | 1, 21 | .718 | .406 | | -.013 |
| | T*L | 1.39, 29.13 | 1.597 | .221 | (GG) | .026 |
| | G*T*L | 1.39, 29.13 | 1.821 | .187 | (GG) | .036 |

Abbreviation: G*T – group*task interaction, G*L – group*laterality interaction, T*L – task*laterality interaction, G*T*L – group*task*laterality interaction, *adj* – adjusted partial eta squared, GG – Greenhouse–Geisser corrected.

***Table S4*** Descriptive data for behavioural cognitive-related outcome measures separated by groups, task conditions and stimulus-response laterality.

| **Measure** | **Stimulus-response** | **Task condition** | **HC: M (± SD)** | **PD: M (± SD)** |
|---|---|---|---|---|
| Reaction time [s] | Ipsilateral | DT-wide | 0.483 (± 0.061) | 0.496 (± 0.066) |
| | | DT-narrow | 0.477 (± 0.057) | 0.498 (± 0.080) |
| | | ST-visual | 0.509 (± 0.051) | 0.490 (± 0.073) |
| | Contralateral | DT-wide | 0.529 (± 0.047) | 0.526 (± 0.087) |
| | | DT-narrow | 0.533 (± 0.055) | 0.534 (± 0.052) |
| | | ST-visual | 0.541 (± 0.052) | 0.516 (± 0.075) |
| Error rates [%] | Ipsilateral | DT-wide | 0.066 (± 0.070) | 0.074 (± 0.053) |
| | | DT-narrow | 0.059 (± 0.057) | 0.082 (± 0.074) |
| | | ST-visual | 0.092 (± 0.080) | 0.069 (± 0.064) |
| | Contralateral | DT-wide | 0.163 (± 0.115) | 0.150 (± 0.149) |
| | | DT-narrow | 0.186 (± 0.111) | 0.119 (± 0.084) |
| | | ST-visual | 0.134 (± 0.093) | 0.116 (± 0.091) |

Abbreviation: ST – single task, DT – dual task, wide – 80 cm lane, narrow – 40 cm lane, HC – healthy controls, PD – people with Parkinson’s disease.

***Table S5*** Mixed between-within ANOVA results for the subjective workload measure.

| Measure | Factor | F (1, 22) | *p* | adj |
| --- | --- | --- | --- | --- |
| NASA-TLX | Group | 2.063 | .165 | .044 |
| | Task | 41.08 | **<.001** | **.635** |
| | Width | 4.110 | .055 | .119 |
| | G*T | 0.363 | .553 | -.029 |
| | G*W | 0.718 | .406 | -.012 |
| | T*W | 0.128 | .724 | -.039 |
| | G*T*W | 1.105 | .305 | .005 |

Abbreviation: G*T – group*task interaction, G*W – group*width interaction, T*W – task*width interaction, G*T*W – group*task*width interaction, *adj* – adjusted partial eta squared.

***Table S6*** Descriptive data for subjective workload separated by groups and task conditions.

| Measure | Task condition | HC: M (± SD) | PD: M (± SD) |
| --- | --- | --- | --- |
| NASA-TLX [points] | ST-wide | 3.000 (± 2.633) | 4.061 (± 2.201) |
| | ST-narrow | 3.359 (± 3.981) | 4.818 (± 2.646) |
| | DT-wide | 6.308 (± 3.785) | 8.864 (± 3.803) |
| | DT-narrow | 7.167 (± 3.711) | 8.606 (± 2.983) |

Abbreviation: ST – single task, DT – dual task, wide – 80 cm lane, narrow – 40 cm lane, HC – healthy controls, PD – people with Parkinson’s disease.

***Table S7*** *Dopaminergic medication and levodopa equivalent dose of participants with PD at the time of testing*

| ID | Dopaminergic medication at testing (daily dose) | Levodopa equivalent dose (mg/day) |
| --- | --- | --- |
| PDP02 | Levodopa/benserazide 100/25 mg ×3; rasagiline 1 mg | 400 |
| PDP03 | None (drug-naïve) | 0 |
| PDP04 | Levodopa/carbidopa 100/25 mg ×3 | 300 |
| PDP05 | Levodopa/carbidopa 100/25 mg ×3; rasagiline 1 mg | 400 |
| PDP06 | Levodopa/carbidopa CR 100/25 mg ×3; rasagiline 1 mg | 325 |
| PDP08 | Levodopa/carbidopa 250 mg (1 + ½ + 1 tablet of 100/25 mg) | 250 |
| PDP10 | Levodopa/carbidopa 400 mg (1½ + 1½ + 1 tablet of 100/25 mg) | 400 |
| PDP11 | Levodopa/carbidopa 200 mg (1 + ½ + ½ tablet of 100/25 mg); rotigotine 8 mg/24 h | 440 |
| PDP13 | Levodopa/carbidopa 200 mg (1 + ½ + ½ tablet of 100/25 mg); selegiline 5 mg | 250 |
| PDP21 | Levodopa/benserazide 275 mg (¾ + ¾ + ¾ + ½ tablet of 100/25 mg); selegiline 5 mg | 325 |
| PDP22 | Levodopa/carbidopa 100/25 mg ×2; rasagiline 1 mg | 300 |
| **M ± SD (medicated, n = 10)** | | **339.0 ± 67.2** |

*Note.* Levodopa equivalent dose was calculated using the conversion factors of Jost et al. (2023): immediate-release levodopa × 1, controlled-release levodopa × 0.75, rasagiline × 100, oral selegiline × 10, rotigotine × 30. Medication was stable at the time of testing, and participants attended the sessions in their usual ON state. CR – controlled release.

**Figure S1** *Participant flow through the study*

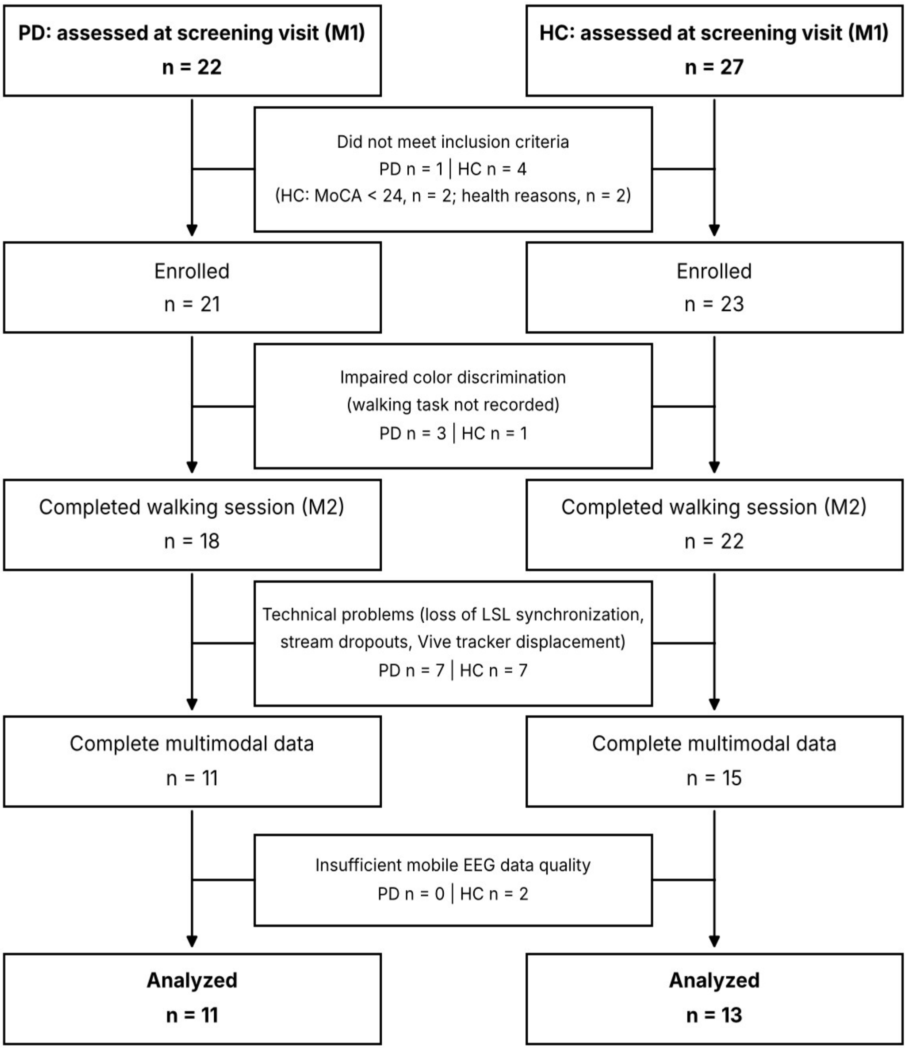



Note. M1 – screening visit, M2 – walking session, MoCA – Montreal Cognitive Assessment, LSL – Lab Streaming Layer, PD – people with Parkinson’s disease, HC – healthy controls.
